# A bounded framework for contextual interpretation of laboratory results: from clinical reasoning to patient-facing communication

**DOI:** 10.64898/2026.12.25.26371448

**Authors:** Edward A. Rose, Steven E. Rose

## Abstract

**Objective:** To describe the clinical reasoning that informed HealthRadar, a rules-based prototype for explaining laboratory results to patients, and to show how the available evidence limits what a summary can say.

**Methods:** We organized the design around three questions patients may ask about urgency, the meaning of related results, and the next step. We applied the framework to selected findings from four fictional profiles. In a paired illustration, we changed one electrolyte value while holding the other findings constant.

**Findings:** The examples illustrate four distinct decisions. A fasting glucose value and hemoglobin A1c can convey different information about the same process. A cluster of lipid and liver findings can justify joint review without identifying a cause. A single creatinine value leaves the course of a possible kidney problem uncertain. In the paired example, changing potassium altered the proposed timing of assessment while the reason to address cholesterol remained.

**Interpretation:** A patient-facing summary makes two judgments that readers need to distinguish. One concerns the explanation that the evidence supports. The other concerns which finding deserves attention first. Uncertainty about the cause can coexist with a clear need for action.

**Conclusion:** An explicit account of the reasoning behind a laboratory summary gives reviewers a way to examine its claims, omissions, and follow-up language. Whether patients understand the intended action and timing requires independent study.

## Introduction

In a fictional example, a patient sees a fasting glucose of 93 mg/dL and a hemoglobin A1c of 7.3% in the same report. Which result deserves more weight? A definition of each test may help, but the patient’s question concerns the relationship between them. The answer depends in part on the different periods of time the two measurements represent.

Patients have described difficulty judging the significance of an abnormal result and deciding what to do next.^**1,2**^ In a multisite survey, most respondents preferred immediate access to results, even before speaking with a clinician.^**3**^ How a portal displays a result can influence the attention it receives and the risk a reader perceives.^**4,5**^

Clinicians often look beyond the current panel. In interviews about chronic care, physicians described examining trends alongside other investigations, illnesses, and treatments.^**6**^ Patients may have access to only part of that context. A study of 276 adults found moderate overall comprehension of laboratory results.^**7**^ Automated explanations pose a further problem. A system can correctly recognize an abnormal value and still give an inaccurate or incomplete account of its significance.^**8,9**^

We developed HealthRadar to explore how much of the reasoning behind a laboratory summary could be made explicit. We use the term “bounded” to mean that a summary limits each claim to what the available findings and clinical context support. The boundary applies to reassurance as well as to statements about disease.

We began with the questions a patient might ask in a conversation about a report. We then worked backward from each question to the clinical judgments needed to answer it and the information each judgment would require. The resulting framework describes the intended reasoning. HealthRadar was its first implementation.

### Three questions a report should address

| **Patient question** | **Clinical reasoning required** |
|---|---|
| **“Am I OK right now?”** | Decide whether a finding warrants timely attention. Explain what the panel cannot establish about the person’s present condition. |
| **“What do these results mean together?”** | Identify relationships, account for apparently conflicting evidence, and distinguish a possible explanation from an established cause. |
| **“What should I do next?”** | Identify the first action and its timing when justified. If timing depends on missing information, say what needs clarification and who can help. |

The three questions organize the communication. A clinician may answer them in a different order while reasoning through the case. For example, recognizing that a necessary comparison is missing may change both the opening sentence and the proposed next step.

## The clinical reasoning framework

Consider a laboratory flag, a clinical interpretation, and a recommendation. Each makes a different claim. A flag describes the relationship of a measurement to a reference interval. Interpretation adds a judgment about its significance in context. A recommendation adds a judgment about what action is warranted and when. Each transition requires a reason.

### Establish what can be interpreted

Identify the measurement, its units, the relevant comparison, and the circumstances of collection. A missing result cannot supply reassurance. If fasting status is unknown, a glucose value may still be reported, but a conclusion that specifically requires a fasting sample must wait. A limitation affecting one measurement need not silence an unrelated finding.

### Group related findings and test the explanation

One finding can contribute to several lines of reasoning. An aminotransferase elevation may invite review of other liver tests and also prompt consideration of metabolic risk. Grouping makes a question easier to see. It does not establish that the findings share a cause. A reviewer should be able to name the additional observation that would distinguish plausible explanations.

For each proposed statement, ask whether the values directly support it, whether it depends on a missing fact, or whether the panel cannot answer the question at all. If two observations seem to conflict, first check whether they measure the same thing over the same period. The first example illustrates this distinction.

### Choose the priority and preserve secondary findings

Severity describes the significance assigned to a finding or pattern. Urgency describes how quickly someone may need to act. The process that best explains the largest number of abnormalities may have little bearing on the first action. A single electrolyte result can set the timetable even when a metabolic pattern accounts for most of the flagged values.

A practical way to test the choice is to ask what would change if the leading result were removed. If another issue would then merit follow-up, it belongs in the summary even when it does not lead. This gives the report one first action while preserving other work that remains.

### Check the wording against the decision

The opening should convey the priority. The explanation should identify the evidence and its limits. The closing should make the next step intelligible. Read the first and last sentences together. A reader who sees only the headline should not take away a different timetable from someone who reads the entire report.

**For the reader** “A single result cannot tell us how long this has been happening. Comparing it with your earlier tests would help answer that question.”

## How the framework informed HealthRadar

The original spreadsheet prototype separated the selection of findings from the assembly of text. It accepted a single profile and organized findings into metabolic, renal, hepatic, endocrine, and hematologic groups. Explicit rules assigned significance to individual results and combinations of results. A hierarchy then guided the selection of a communication priority.

The prototype used five levels to choose language about follow-up. A separate report formula could modify the default text for selected combinations of findings. The levels below summarize the intent of the stored templates. They do not estimate the probability of disease or establish a safe interval for an individual patient.

**Table 1.** Communication objectives in the prototype.

| **Level** | **Purpose of the message** | **Question for a reviewer** |
|---|---|---|
| **1** | Provide limited reassurance and preserve routine care. | Does the reassurance apply only to findings actually assessed? |
| **2** | Acknowledge minor deviations. | Does the explanation say why they receive less emphasis? |
| **3** | Identify a concern for planned follow-up. | Is the reason for discussion clear even if no immediate action is proposed? |
| **4** | Bring a concern to clinical attention promptly. | Could a reader mistake the wording for permission to wait until a routine visit? |
| **5** | Convey a need for immediate assessment. | Does any later sentence weaken the opening instruction? |

Source HealthRadar v0.9, Text\_Library, cells A74–B88. The objectives are paraphrases. The review questions are proposed here.

### Approach to the worked examples

We selected four profiles from a development set of 50 fictional cases to illustrate different reasoning problems. We show only the measurements needed for each question. The examples are partial explanations, so they cannot establish the priority of an entire panel. We did not assign historical tiers or reconstruct individual reports.

We composed the patient-facing passages for this paper. The examples distinguish recorded values from assumptions introduced for teaching. Supplement S1 examines a separate implementation problem affecting two scoring rules. Its results do not determine the wording or priority in these cases.

## Worked examples

### 1. When two measurements tell different stories

#### Findings

HR-004, the opening example, records fasting glucose of 93 mg/dL, hemoglobin A1c of 7.3%, and use of diabetes medication. The profile supplies neither an individual treatment goal nor a series of home glucose readings.

#### Reasoning

The fasting result describes one moment. A1c generally reflects glucose exposure over roughly two to three months.^**10**^ The fasting value cannot establish what happened after meals or on other days. A1c alone cannot locate periods of higher glucose. Neither measurement establishes that the person missed medication or needs a change in dose.

**For the reader** “Your blood sugar was 93 mg/dL when the sample was taken. Your A1c of 7.3% gives a longer view. Both results can be accurate. A useful question for your diabetes team is how the A1c compares with your own goal and any readings you have from other times of day.”

The reassuring feature is specific to the time of collection. It cannot support a broader assurance that glucose has been within the person’s target range throughout the preceding months.

### 2. When several findings invite one explanation

#### Findings

HR-019 records triglycerides of 294 mg/dL, HDL cholesterol of 33 mg/dL, alanine aminotransferase (ALT) of 66 U/L, and aspartate aminotransferase (AST) of 67 U/L.

#### Reasoning

The lipid pattern gives a clinician a reason to consider metabolic factors when assessing the liver enzyme elevations. The same enzyme results may have other explanations. These four measurements do not demonstrate fat in the liver or establish a cause of liver injury. Previous results, medication and alcohol histories, and further assessment may change the interpretation.^**11**^

**For the reader** “Your triglycerides are high and your HDL cholesterol is low. Two liver enzymes are also elevated. These findings can occur together, but the blood tests alone cannot tell us whether they have the same cause. A reasonable next step is to review them together with your clinician and compare them with earlier results.”

The summary can connect the findings without naming a disease. The next question concerns what would explain the pattern, rather than how to treat an assumed diagnosis.

## Worked examples continued

### 3. When the missing result is a previous result

#### Findings

HR-003 records creatinine of 1.80 mg/dL in a 57-year-old man. The fictional record supplies no earlier creatinine, reported estimated glomerular filtration rate, urine albumin result, or symptom history.

#### Reasoning

The value raises a question about filtration. The distinction between a recent rise and a longstanding finding changes the clinical question and may change the timing of review. A chronic diagnosis requires evidence of duration.^**12**^ The available information supports seeking comparison data but cannot establish that waiting for a routine visit is safe.

**For the reader** “Your creatinine is elevated at 1.80 mg/dL. This test helps assess how well your kidneys filter blood. We cannot tell from this report whether the result has changed recently. Please contact the clinician who ordered the test promptly to review it alongside any earlier kidney results.”

### 4. When one result changes what comes first

#### Paired example

HR-028 records potassium of 5.5 mmol/L and LDL cholesterol of 161 mg/dL. For this illustration only, assume an unexpected outpatient result in a clinically well adult without suspected acute kidney injury. In a second, constructed version, change only potassium to 6.5 mmol/L. These assumptions and the second value are additions to the source case.

We used the UK Kidney Association community guidance to illustrate timing.^**13**^ It recommends repeating an unexpected potassium of 5.5–5.9 mmol/L within three days or as soon as feasible. At 6.5 mmol/L or higher it recommends immediate hospital assessment and treatment. Acute illness can warrant hospital assessment even at lower values. Local protocols may differ.

| **Potassium** | **Illustrative patient-facing opening** |
|---|---|
| **5.5 mmol/L** | “Your potassium is higher than expected. Please contact the ordering team today to arrange a repeat test within three days. Your LDL cholesterol also needs a separate discussion.” |
| **6.5 mmol/L** | “Your potassium is high enough to affect your heart rhythm. Please seek emergency assessment at a hospital now. The cholesterol result can be discussed after the potassium has been addressed.” |

The same-day call is an illustrative way to arrange repeat testing. Only the first potassium value belongs to HR-028. The two messages illustrate the framework and were not generated by HealthRadar.

## Discussion

In the first example, the reader might reasonably ask which glucose result to believe. A more useful response explains why both can be true. In the last example, knowing precisely why potassium is elevated is unnecessary to communicate the need for immediate assessment at 6.5 mmol/L. These cases illustrate why certainty about an explanation and certainty about an action should be judged separately.

### When to withhold a conclusion

Withholding a conclusion can be informative if the report names the missing evidence. “We cannot tell whether this is new” identifies a question that a previous creatinine measurement might answer. A generic disclaimer leaves the reader to work out what is uncertain and whether anything needs attention in the meantime.

Reassurance deserves the same discipline. A fasting glucose value can support a statement about the moment of sampling. Reassurance about a person’s overall health would require substantially more information. Even when every sentence is defensible in isolation, their sequence can imply a priority that the findings do not support.

### How to evaluate the framework

Display experiments suggest that seemingly small choices matter. Substituting a treatment goal for a standard range improved understanding in one hypothetical A1c scenario but showed no detectable benefit in another.^**14**^ Marking a level associated with harm altered perceived urgency for some near-normal results.^**15**^ Narrative summaries deserve similar scrutiny.

A first study could give independent clinicians paired profiles before they see any proposed wording. For each pair, reviewers would identify which conclusions are justified, which must be withheld, the first action, and its acceptable timing. They would record disagreements before discussing them. A change in one input should alter only the claims or actions that depend on it.

A separate study could randomly assign readers to a conventional report or a contextual summary of the same findings. Readers would explain what they would do first, when they would act, and what else requires attention. A useful primary outcome would be the proportion whose stated action and timing fall within the previously specified range. Unsupported diagnoses, false reassurance, and missed secondary findings warrant separate reporting.

### Conclusion

The reasoning behind a laboratory summary becomes open to examination when the reader can see why findings belong together, why one concern comes first, and where the evidence runs out. HealthRadar offers one way to organize that reasoning. Its value to patients remains an empirical question.

## Supporting information

Supplement S1. Implementation fidelity in two HealthRadar scoring rules

Fictional case inputs, paired potassium example, and reproducibility data and code for Supplement S1

## Scope, provenance, and declarations

### Limitations

This is a framework description with worked examples. We selected cases for their teaching value after reviewing the available profiles. The four excerpts do not measure how often the reasoning succeeds or fails. We supplied context in the potassium example to make the effect of a single change interpretable. In practice, obtaining that context is part of the clinical task.

The historical prototype did not implement every safeguard described here. Checks for missing or implausible values varied across formulas. We could not reconstruct all calculations linking laboratory inputs to communication tiers and final text from the extracted logic alone. The examples cannot establish clinical accuracy, patient understanding, safety, or performance of a later system.

### Data provenance and ethics

Edward A. Rose reports that ChatGPT generated the 50 fictional profiles independently of actual patient cases and that he reviewed the profiles for plausibility. The original generation logs and exact model version were unavailable. We used fictional inputs for the illustrations and the separate calculation in Supplement S1. No participant outcomes, survey responses, or clinician ratings are analyzed here.

Earlier development work included an investigation that accessed a mixed archive during profile matching and evaluated user-submitted laboratory data. We cannot determine the extent to which that experience influenced the original rules. The project did not undergo formal ethics review. No documented determination of the review requirements for that investigation was available. Rose recalls consent to research use. The original consent language and collection records could not be located.

### Author contributions and support

#### Contributions

Both authors conceived the project and developed the methodology. Edward A. Rose developed the clinical rules, oversaw implementation, evaluated the prototype, and drafted the original manuscript. Both authors reviewed earlier versions.

#### Funding

The authors funded this work themselves and received no external funding. Twenty Poms, LLC, had no role in the work.

#### Use of AI

ChatGPT assisted with fictional case generation, drafting, and editing. ChatGPT and Codex assisted with formula inspection, programming, and computational checks. The authors retain responsibility for the work.

#### Data availability

The accompanying ZIP contains the example inputs, the constructed potassium comparison, and the data and code for Supplement S1.

