## Supplement S1. Implementation fidelity in two HealthRadar scoring rules for "A bounded framework for contextual interpretation of laboratory results: from clinical reasoning to patient-facing communication"

#### What the spreadsheet error changed

Two spreadsheet expressions used the age field when selecting sex-specific thresholds for creatinine and ferritin. The error could leave a score looking ordinary because a numerical age matched neither sex label. The formulas then evaluated the remaining conditions, including their fallback rules.

We asked whether the same fictional measurements would receive different internal scores if the formulas read the intended field. The comparison concerns the implementation of a rule. It cannot establish whether the rule itself is clinically appropriate.

#### Paired simulation

We used all 50 fictional development profiles. For each analyte, we evaluated the original expression and changed only the sex selector from column B (age) to column C (sex). We mapped M and F to the labels used by the formulas. We held the shared suppression flag false in both runs. Missing measurements yielded blanks. Zero was a valid score.

A restricted spreadsheet interpreter and separately coded decision rules agreed on all 200 evaluations (50 profiles × 2 analytes × 2 conditions), including 26 blank outputs. We used no cached workbook scores or user submissions as inputs.

#### Table S1. Changes after correcting the field reference

| Comparison | Changed / evaluable | What changed |
| --- | --- | --- |
| **Creatinine** | 5/50 (10.0%) | Five scores rose from 0 to 2. |
| **Ferritin** | 9/37 (24.3%) | Eight rose from 0 to 2 and one from 0 to 1. |
| **At least one score** | 12/50 (24.0%) | Three changed for creatinine alone, seven for ferritin alone, and two for both. |
| **Both scores** | 2/37 (5.4%) | Only profiles with both measurements were evaluable for this comparison. |

Thirteen profiles lacked ferritin values. Those profiles contributed their creatinine results to the comparison of available scores. The counts describe this development set and cannot estimate prevalence in patients.

### Tracing a single score

HR-006 represents a fictional 40-year-old woman with ferritin of 238 ng/mL and creatinine of 0.88 mg/dL. The two calculations below use identical measurements. The thresholds are historical software settings. They are included solely to explain the calculation.

| Decision | Original expression | Corrected expression |
| --- | --- | --- |
| **Selector** | The expression reads 40 from the age column. | The expression reads “female” from the sex column. |
| **Branch** | Neither sex-specific condition matches. The value does not reach the fallback threshold of 300 ng/mL. | The value reaches the configured female level 2 threshold of 200 ng/mL. |
| **Ferritin score** | 0 | 2 |
| **Creatinine score** | 0 | 0 |

#### Where the reconstruction ends

A numerical score is only one input to a communication decision. The archived tier expression also depends on five calculations whose definitions were unavailable in the recovered extracts. These cover hemoglobin (FK), sodium (FL), potassium (FM), white blood cell count (FS), and a combined score (CW). The narrative expressions require further inputs.

An earlier replay held stored intermediate values fixed. That exercise answers a different question from recalculating every input from the fictional measurements. We excluded those stored values from this simulation. Consequently, we draw no conclusion about whether a headline, a communication tier, or a recommendation changed.

#### Implications for testing

A check that rejected only missing or nonnumeric outputs would have accepted every changed score in Table S1. Tests should also verify which input selects a threshold and how the rule behaves at the boundary. Each downstream decision requires its own test. A broader review of rule-based decision support malfunctions provides context for this distinction.[1]

#### Reproducibility

In the simulation folder of the accompanying ZIP, run python3 -B run.py with Python 3.10 or newer. The script recalculates scores.csv from profiles.csv, rules.json, and thresholds.json using the supplied interpreter. The cases folder documents the separate teaching examples in the main paper.

1. Thayer JG, Franklin A, Miller JM, et al. A scoping review of rule-based clinical decision support malfunctions. J Am Med Inform Assoc. 2024;31(10):2405–2413. doi:10.1093/jamia/ocae187
