## Supplementary material for "A bounded framework for contextual interpretation of laboratory results: from clinical reasoning to patient-facing communication": Fictional case inputs, paired potassium example, and reproducibility data and code for Supplement S1: README.txt

HealthRadar | Clinical reasoning framework
Research illustrations for author review

cases/worked-examples.csv
Selected fields from four fictional profiles in synthetic_profiles.csv of HR-50-SUPP-002. These are excerpts, not complete panels. No historical report text is included. HR-004's diabetes medication indicator does not specify a drug, dose, or personal target. HR-003 has no reported eGFR or longitudinal comparison in the fictional profile. For both versions of HR-028 the assumed unexpected outpatient finding, clinical wellness, and absence of suspected acute kidney injury are teaching assumptions. Only the second potassium concentration was constructed. It is not a fifth source case. The illustrative messages appear in the paper.

simulation/
Unchanged contents of HR-50-SIM-001.zip. See simulation/README.md. This separate software experiment in Supplement S1 has no role in generating the four explanations in the paper. Run python3 -B run.py from the simulation folder to reproduce scores.csv. Requires Python 3.10 or newer and no external packages.

The fictional profiles are described by the authors as independently generated. Original prompt logs were unavailable. The files contain no mixed-source workbooks or stored patient reports. These illustrations do not constitute a clinical decision tool.
