## Supplementary material for "A bounded framework for contextual interpretation of laboratory results: from clinical reasoning to patient-facing communication": Fictional case inputs, paired potassium example, and reproducibility data and code for Supplement S1: formula_eval.py

```
"""Restricted historical-formula interpreter. No Excel installation or external I/O.
Supports only operations exercised by the supplied research formulas; not a general
spreadsheet engine and not a clinical implementation. No Python eval is used.
"""
import re
from decimal import Decimal
TOKEN=re.compile(r'\s*("(?:[^"]|"")*"|\d+(?:\.\d+)?|[A-Za-z_$][A-Za-z_0-9.$]*(?:![A-Za-z_$][A-Za-z_0-9.$]*(?::[A-Za-z_$][A-Za-z_0-9.$]*)?)?(?::[A-Za-z_$][A-Za-z_0-9.$]*)?|<=|>=|<>|[=<>+*/&(),-])')
class FormulaError(Exception):pass
class Parser:
 def __init__(self,s):
  s=s.lstrip('=');self.tokens=[];pos=0
  while pos<len(s):
   if not s[pos:].strip():break
   m=TOKEN.match(s,pos)
   if not m:raise FormulaError('Unsupported token '+s[pos:pos+40])
   self.tokens.append(m[1]);pos=m.end()
  self.i=0
 def take(self):t=self.tokens[self.i];self.i+=1;return t
 def peek(self):return self.tokens[self.i] if self.i<len(self.tokens) else None
 def parse(self,minp=0):
  tok=self.take()
  if tok=='(':
   a=self.parse();assert self.take()==')'
  elif tok=='-':a=('neg',self.parse(5))
  elif tok.startswith('"'):a=('literal',tok[1:-1].replace('""','"'))
  elif tok[0].isdigit():a=('literal',Decimal(tok))
  elif self.peek()=='(':
   self.take();args=[]
   if self.peek()!=')':
    while True:
     args.append(self.parse())
     if self.peek()!=',':break
     self.take()
   assert self.take()==')';a=('call',tok.upper().replace('_XLFN.',''),args)
  else:a=('name',tok)
  prec={'=':1,'<>':1,'<':1,'>':1,'<=':1,'>=':1,'&':2,'+':3,'-':3,'*':4,'/':4}
  while self.peek() in prec and prec[self.peek()]>=minp:
   op=self.take();a=('op',op,a,self.parse(prec[op]+1))
  return a
 def whole(self):
  a=self.parse();assert self.i==len(self.tokens);return a

def num(x):
 if x in ('',None):return Decimal(0)
 if isinstance(x,bool):return Decimal(int(x))
 return Decimal(str(x))
def txt(x):
 if x is None:return ''
 if isinstance(x,bool):return 'TRUE' if x else 'FALSE'
 if isinstance(x,Decimal):return format(x,'f').rstrip('0').rstrip('.') if '.' in format(x,'f') else str(x)
 return str(x)
def number(x):return isinstance(x,(int,float,Decimal)) and not isinstance(x,bool)
def flat(xs):
 for x in xs:
  if isinstance(x,list):yield from flat(x)
  else:yield x
class Evaluator:
 def __init__(self,cells,config,text):self.cells=cells;self.tables={'CONFIG':config,'TEXT_LIBRARY':text}
 def calc(self,formula):return self.run(Parser(formula).whole(),{})
 def run(self,a,env):
  kind=a[0]
  if kind=='literal':return a[1]
  if kind=='name':
   name=a[1].replace('$','');key=name.lower()
   if key in env:return env[key]
   if key in ['true','false']:return key=='true'
   if '!' in name:return name
   if ':' in name:
    lo,hi=name.split(':');m=re.fullmatch(r'([A-Z]+)(\d+)',lo);n=re.fullmatch(r'([A-Z]+)(\d+)',hi)
    if not m or not n or m[2]!=n[2]:raise FormulaError('Unsupported range '+name)
    def col(c):
     out=0
     for v in c:out=out*26+ord(v)-64
     return out
    def label(v):
     out=''
     while v:v,t=divmod(v-1,26);out=chr(65+t)+out
     return out
    return [self.cells.get(label(i)+m[2],'') for i in range(col(m[1]),col(n[1])+1)]
   if name in self.cells:return '' if self.cells[name] is None else self.cells[name]
   raise FormulaError('Unbound name '+name)
  if kind=='neg':return -num(self.run(a[1],env))
  if kind=='op':
   op=a[1];x=self.run(a[2],env);y=self.run(a[3],env)
   if op=='&':return txt(x)+txt(y)
   if op in ['+','-','*','/']:
    x,y=num(x),num(y)
    return {'+':lambda:x+y,'-':lambda:x-y,'*':lambda:x*y,'/':lambda:x/y}[op]()
   if op in ['=','<>']:
    equal=(x.lower()==y.lower()) if isinstance(x,str) and isinstance(y,str) else x==y
    return equal if op=='=' else not equal
   if x in ('',None):x=0
   if y in ('',None):y=0
   if number(x) and number(y):x,y=num(x),num(y)
   return {'<':lambda:x<y,'>':lambda:x>y,'<=':lambda:x<=y,'>=':lambda:x>=y}[op]()
  fn,args=a[1],a[2]
  ev=lambda x:self.run(x,env)
  if fn=='IF':return ev(args[1]) if ev(args[0]) else ev(args[2])
  if fn=='IFS':
   for i in range(0,len(args),2):
    if ev(args[i]):return ev(args[i+1])
   raise FormulaError('IFS no match')
  if fn=='LET':
   local=dict(env)
   for i in range(0,len(args)-1,2):local[args[i][1].lower()]=self.run(args[i+1],local)
   return self.run(args[-1],local)
  if fn=='ISNUMBER':
   try:return number(ev(args[0]))
   except FormulaError:return False
  vals=[ev(x) for x in args]
  if fn=='XLOOKUP':
   table=self.tables[vals[1].split('!')[0].upper()];key=txt(vals[0]).casefold()
   return next((v for k,v in table.items() if k.casefold()==key),vals[3] if len(vals)>3 else '')
  if fn=='AND':return all(vals)
  if fn=='OR':return any(vals)
  if fn=='NOT':return not vals[0]
  if fn=='LOWER':return txt(vals[0]).lower()
  if fn=='TRIM':return ' '.join(txt(vals[0]).split())
  if fn=='LEN':return len(txt(vals[0]))
  if fn=='SUBSTITUTE':return txt(vals[0]).replace(txt(vals[1]),txt(vals[2]))
  if fn=='SEARCH':
   n=txt(vals[1]).lower().find(txt(vals[0]).lower())
   if n<0:raise FormulaError('SEARCH not found')
   return n+1
  if fn=='CHAR':return chr(int(vals[0]))
  if fn=='N':return int(vals[0]) if isinstance(vals[0],bool) else vals[0] if number(vals[0]) else 0
  if fn=='TEXTJOIN':return txt(vals[0]).join(txt(v) for v in flat(vals[2:]) if not vals[1] or v not in ('',None))
  if fn=='MAX':return max([num(v) for v in flat(vals) if number(v)] or [Decimal(0)])
  if fn=='COUNT':return sum(number(v) for v in flat(vals))
  if fn=='COUNTA':return sum(v is not None for v in flat(vals))
  raise FormulaError('Unsupported function '+fn)
```
