## Supplementary material for "A bounded framework for contextual interpretation of laboratory results: from clinical reasoning to patient-facing communication": Fictional case inputs, paired potassium example, and reproducibility data and code for Supplement S1: README.md

# HR-50-SIM-001 | HealthRadar simulation for author review

Run python3 -B run.py in this directory with Python 3.10 or newer, using the standard library. This overwrites scores.csv with paired scores. Blank fields indicate missing measurements or scores. Zero is a valid score. The first selector uses age, and the second uses sex. Score categories are software outputs with no clinical validation.

profiles.csv contains five columns from the 50 fictional development profiles in HR-50-SUPP-002 (synthetic_profiles.csv). Case_ID identifies a fictional case. Age is in years. Sex codes M and F map to male and female. Creatinine is in mg/dL and ferritin in ng/mL. Edward A. Rose reports that ChatGPT generated these profiles independently of real cases and that he reviewed them for plausibility. The original generation logs were unavailable.

rules.json contains two software expressions (FR and FT) from historical_formulas_HR006.json. Row 15 identifies the formula template used for every simulation. No case-specific values are embedded in those expressions. thresholds.json contains only the 13 configuration entries the expressions read. formula_eval.py interprets this subset of spreadsheet syntax. run.py also implements the rules directly and checks agreement. The code and specifications were adapted from HR-50-SUPP-002. The earlier investigation used a mixed development archive. This analysis does not access that archive or use its cached results.

B15 = age, C15 = sex label, P15 = creatinine, V15 = ferritin. FI15 is fixed to false by design. No communication tier or patient message is computed. The simulation assesses formula behavior only.
