## Supplementary material for "A bounded framework for contextual interpretation of laboratory results: from clinical reasoning to patient-facing communication": Fictional case inputs, paired potassium example, and reproducibility data and code for Supplement S1: run.py

```
import csv,json
from decimal import Decimal
from pathlib import Path
from formula_eval import Evaluator
ROOT=Path(__file__).resolve().parent
D=lambda v:Decimal(str(v))
def read(n):return json.loads((ROOT/n).read_text())
def explicit_creat(value,sex,c):
 if value is None:return ''
 v=D(value);s=str(sex).strip().lower()
 if v>=D(c['Creatinine_level5_high']):return 5
 for label in ['male','female']:
  if s==label and v>=D(c['Creatinine_level3_'+label]):return 3
 for label in ['male','female']:
  if s==label and v>D(c['Creatinine_'+label]):return 2
 if v>=D(c['Creatinine_level3_male']):return 3
 if v>D(c['Creatinine_male']):return 2
 return 0

def explicit_ferritin(value,sex,c):
 if value is None:return ''
 v=D(value);s=str(sex).strip().lower()
 if v>=D(c['Ferritin_level3_high']):return 3
 for label in ['female','male']:
  if s==label and v>=D(c['Ferritin_level2_high_'+label]):return 2
 if v<=D(c['Ferritin_level2_low']):return 2
 for label in ['female','male']:
  if s==label and v>D(c['Ferritin_normal_high_'+label]):return 1
 for label in ['female','male']:
  if s==label and v<D(c['Ferritin_normal_low_'+label]):return 1
 if v>=D(c['Ferritin_level2_high_male']):return 2
 if v>D(c['Ferritin_normal_high_male']):return 1
 if v<D(c['Ferritin_normal_low_female']):return 1
 return 0


def run():
 rules=read('rules.json')
 c=read('thresholds.json')
 results=[]
 with (ROOT/'profiles.csv').open() as src:
  for p in csv.DictReader(src):
   age=int(p['Age'])
   sex={'M':'male','F':'female'}[p['Sex']]
   value=lambda field: D(p[field]) if p[field] else None
   cr,fe=value('Creatinine'),value('Ferritin')
   cells=dict(B15=age,C15=sex,P15=cr,V15=fe,FI15=False)
   ev=Evaluator(cells,c,{})
   row={'Case_ID':p['Case_ID']}
   for label,selector in [('age',age),('sex',sex)]:
    for col,name,fn,v in [('FR','creatinine',explicit_creat,cr),('FT','ferritin',explicit_ferritin,fe)]:
     formula=rules[col]
     if label=='sex':formula=formula.replace('TRIM(B15)','TRIM(C15)')
     result=ev.calc(formula)
     if result!=fn(v,selector,c):raise ValueError((p['Case_ID'],col,label))
     row[name+'_'+label]=result
   results.append(row)
 if len(results)!=50 or len({r['Case_ID'] for r in results})!=50:raise ValueError('Expected 50 unique cases')
 with (ROOT/'scores.csv').open('w',newline='') as out:
  w=csv.DictWriter(out,fieldnames=list(results[0]));w.writeheader();w.writerows(results)
 changes=[]
 for k in ['creatinine','ferritin']:
  observed=[r for r in results if r[k+'_age']!='']
  ids={r['Case_ID'] for r in observed if r[k+'_sex']!=r[k+'_age']}
  changes.append(ids)
  print(k,len(ids),'of',len(observed))
 a,b=changes
 print('either',len(a|b),'both',len(a&b),'neither',len(results)-len(a|b))
if __name__=='__main__':run()
```
